# Awareness, knowledge and practice of cancer screening among adults in Uzbekistan: a cross-sectional study

**DOI:** 10.64898/2026.12.20.26371063

**Authors:** Asadbek Dadaboev, Azizbek Abdurashidov, Akmaljon Muydinov

## Abstract

**Purpose:** Screening technologies reduce cancer mortality only if people know about and use them. As Uzbekistan introduces organised breast and cervical cancer screening, we assessed awareness, knowledge, attitudes and practices regarding cancer screening among adults and the factors associated with them.

**Methods:** We conducted a cross-sectional survey of 483 adults from all 14 regions of Uzbekistan, recruited by convenience sampling in January–February 2025, using a structured questionnaire. Factors associated with the knowledge score, a positive attitude and ever having been screened were examined with multivariable linear and logistic regression.

**Results:** Only 39.5% of participants had heard of cancer screening, and 7.9% (95% confidence interval 5.8–10.6) had good knowledge. Mammography was recognised by 44.9%, but the Pap test, colonoscopy and prostate-specific antigen test by fewer than one in five; one-third considered computed tomography a screening test. Overall, 26.1% had ever been screened; 36.9% of women aged 45–64 years had had a mammogram, whereas only 3.5% of adults aged ≥45 years had had a colonoscopy. Higher knowledge was independently associated with a medical background, older age, higher education, a personal or family history of cancer and female sex. Knowledge correlated moderately with attitude (Spearman’s ρ = 0.61) but weakly with practice (ρ = 0.27), and participants with a medical background were no more likely to have been screened.

**Conclusions:** Awareness of cancer screening tests in Uzbekistan is low, and knowledge does not translate into screening. Physician-initiated invitation, communication that screening is free, and extension of organised screening to colorectal cancer and to men are needed.

## 1 Introduction

Cancer is a leading and growing cause of death in Uzbekistan [1]. In 2022, an estimated 35,900 new cancer cases and 22,000 cancer deaths occurred in the country [2]. Breast cancer is the most frequently diagnosed cancer among women, followed by cervical cancer, and stomach, lung and colorectal cancers are also among the most common [2, 3]. Organised screening with evidence-based technologies, namely mammography, cervical cytology or human papillomavirus (HPV) testing, stool-based tests and colonoscopy, and low-dose computed tomography (CT) for high-risk smokers, reduces mortality from these cancers [4, 5].

Screening aims to detect cancer or precancerous lesions in asymptomatic people, when treatment is more effective. Screen-detected cancers have consistently better outcomes; for example, five-year survival in colorectal cancer is 83.4% for screen-detected cases compared with 57.5% for those diagnosed after symptoms [6]. The benefit of a screening technology, however, depends on whether people know about it and use it. Even in the United States, only about 14% of cancers are detected by a recommended screening test [7].

Studies from neighbouring and culturally similar countries show that screening participation is limited by low awareness, misconceptions, fear of a cancer diagnosis, embarrassment and cultural norms [8–11]. In Kazakhstan, 68% of rural women had never been screened for cervical cancer, and lack of information about the screening programme was the main reason for non-attendance [8]. In Iran, lack of awareness, misconceptions and taboos surrounding women’s health were key barriers [9]. Knowledge, however, does not automatically translate into action: in Saudi Arabia, 60.4% of adults reported knowing what cancer screening is, but only 8.1% had been screened [12], and in Ghana most women were aware of mammography, yet few had used it [13]. Health education can improve knowledge and attitudes [14], but effective interventions require an understanding of where the gap between knowing and doing lies.

In Uzbekistan, HPV vaccination of 9-year-old girls was introduced into the national immunisation schedule in 2019 [15, 16], and a national programme launched in 2025 offers HPV-based cervical screening and mammography to women in target age groups. However, no data exist on what adults in Uzbekistan know about cancer screening tests, how they view screening, or whether they use these services. This study therefore aimed to (1) assess awareness, knowledge, attitudes and practices (KAP) regarding cancer screening among adults in Uzbekistan; (2) identify socio-demographic and health factors independently associated with each; and (3) examine the relationship between knowledge, attitude and screening practice.

## 2 Materials and methods

### 2.1 Study design and ethics

This cross-sectional survey was conducted among adults in Uzbekistan between 25 January and 3 February 2025 and is reported in accordance with the Strengthening the Reporting of Observational Studies in Epidemiology (STROBE) guidelines [17]. The study was conducted in accordance with the Declaration of Helsinki and was approved by the Ethics Committee of Central Asian University, Tashkent, Uzbekistan (approval code CAU-IRB-2025-031).

### 2.2 Participants and sample size

Participants were eligible if they were citizens of Uzbekistan, aged 18 years or older and able to read the questionnaire in Latin- or Cyrillic-script Uzbek, and if they provided verbal informed consent. The minimum sample size was calculated with Cochran’s formula, n = Z^2^p(1 − p)/E^2^ [18], assuming an expected proportion of 50%, a 95% confidence level and a 5% margin of error, giving a minimum of 385 participants.

A non-probability (convenience) sample was recruited at sites selected purposively to obtain a geographically diverse sample: long-distance trains travelling across Uzbekistan over 10 days, two public polyclinics, rural healthcare centres and one national library. Each participant was briefed individually on the purpose, expected duration and voluntary nature of the survey, and verbal informed consent was obtained; the paper questionnaires were anonymous and self-completed. Of 676 individuals approached, 193 were excluded because they did not meet the eligibility criteria or returned incomplete questionnaires, leaving 483 participants from all 14 administrative regions.

### 2.3 Questionnaire

The structured questionnaire was adapted from instruments used in published studies from Iran, Pakistan and Saudi Arabia [12, 19, 20]. Its content validity was reviewed by two public health specialists and one oncologist, and it was pilot-tested with 16 adults, with the wording revised over seven rounds; pilot participants were not included in the final sample. The questionnaire covered socio-demographic and health characteristics, knowledge, attitudes, screening practice, and perceived barriers, motivators and sources of information (multiple-response items, each analysed as a binary variable). Because respondents in Uzbekistan are often reluctant to disclose personal health problems, personal and family history of cancer were combined into a single question.

### 2.4 Outcome measures

Knowledge was assessed with seven items, each scored 1 for a correct response: having heard of cancer screening (credited only if the participant could name at least one test); recognising mammography, the Pap test, colonoscopy and the prostate-specific antigen (PSA) test as screening tests (one point each); identifying the purpose of screening; and recognising that screening recommendations are age-specific. CT and skin examination were recorded but not scored, because they are not recommended population screening tests for average-risk adults [21, 22]. The score (0–7) was categorised using Bloom’s cut-off [23, 24] as good (6–7), moderate (5) or poor (0–4). Attitude was assessed with four items (considering screening important; feeling somewhat or very confident in one’s knowledge; planning screening within a year; willingness to join screening education programmes), and a score of 3 or 4 was classed as positive. Internal consistency, assessed with the Kuder–Richardson formula 20 (KR-20) [25], was 0.74 for the knowledge scale and 0.60 for the attitude scale, with all item–rest correlations above 0.30 [26].

The primary practice outcome was having ever undergone at least one screening test other than CT. Because age was collected in categories, uptake was also calculated in approximate guideline-eligible groups: mammography in women aged 45–64 years [27], the Pap test in women aged 25–64 years [28], colonoscopy in adults aged ≥45 years [29] and PSA testing in men aged ≥55 years [30].

### 2.5 Statistical analysis

Data were analysed in StataBE 19 (StataCorp, College Station, TX, USA); because only complete questionnaires were included, there were no missing data. Proportions are reported with Wilson 95% confidence intervals (CIs) [31]. Three multivariable models were fitted: linear regression with robust standard errors for the knowledge score (Model 1), and logistic regression for a positive attitude (Model 2) and for ever having been screened (Model 3). The knowledge score was modelled as a continuous outcome because dichotomisation discards information [32] and only 38 participants had good knowledge, too few events for a stable logistic model [33]. All models included the same prespecified covariates: age group, sex, education, marital status, monthly income, place of residence, personal or family history of cancer, chronic illness and medical background (healthcare worker or medical student); Models 2 and 3 also included the knowledge score. Overall associations of multi-category variables were assessed with joint Wald tests, and p-values within each model were adjusted with the Benjamini–Hochberg procedure to control the false discovery rate at 5%.

Multicollinearity was assessed with variance inflation factors (VIF) [34]. The logistic models were assessed for calibration with the Hosmer–Lemeshow test and for discrimination with the area under the receiver operating characteristic curve (AUC) [35, 36]. Residuals of the linear model were examined with a normal Q–Q plot, a residual-versus-fitted plot, the Breusch–Pagan test and Cook’s distance, and linearity of the knowledge score in the logistic models was assessed with quadratic and categorical terms. Correlations between knowledge, attitude and practice were assessed with Spearman’s ρ and interpreted following Schober et al. [37]. All tests were two-sided, with p < 0.05 considered significant. Detailed model results and diagnostics are given in Online Resource 1. An AI language model (Claude, Anthropic) was used to assist with preparing statistical code and editing the manuscript text; all analyses were run and checked by the authors, who take full responsibility for the content.

## 3 Results

### 3.1 Participant characteristics

Of the 483 participants, 243 (50.3%) were men and 240 (49.7%) were women. The largest age group was 18–24 years (35.2%), and 23.7% were aged 45 years or older. Nearly half held a bachelor’s degree (49.3%), most were married (61.9%) and lived in urban areas (64.0%), and one-third reported no personal income (34.4%). Healthcare workers and medical students accounted for 16.6% of the sample, and 28.4% reported a personal or family history of cancer. Participants came from all 14 administrative regions (Table 1, Fig. 1).

**Fig. 1.**
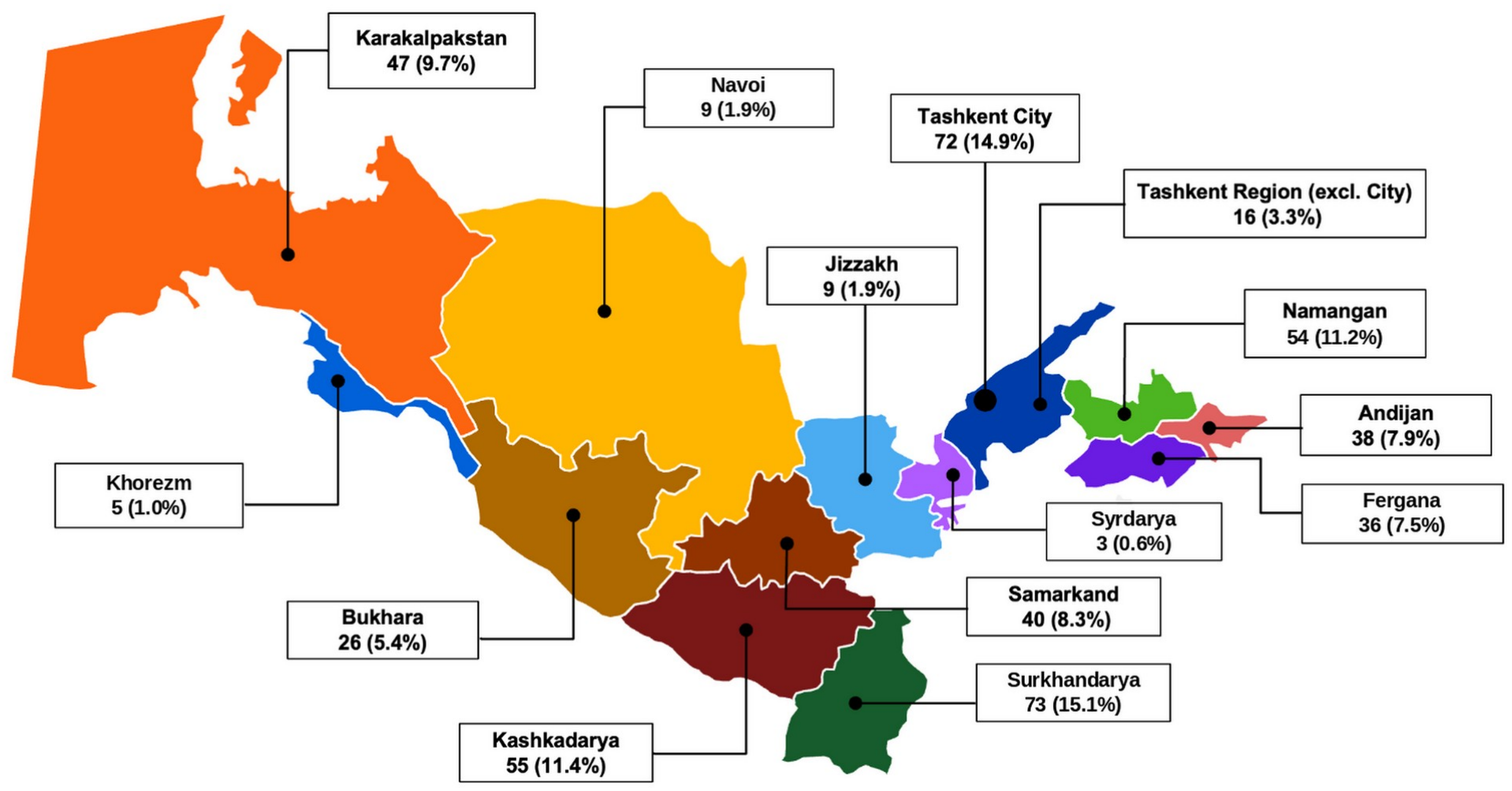
Geographic distribution of study participants by region of residence, Uzbekistan (N = 483). Values are n (%).

**Table 1.**
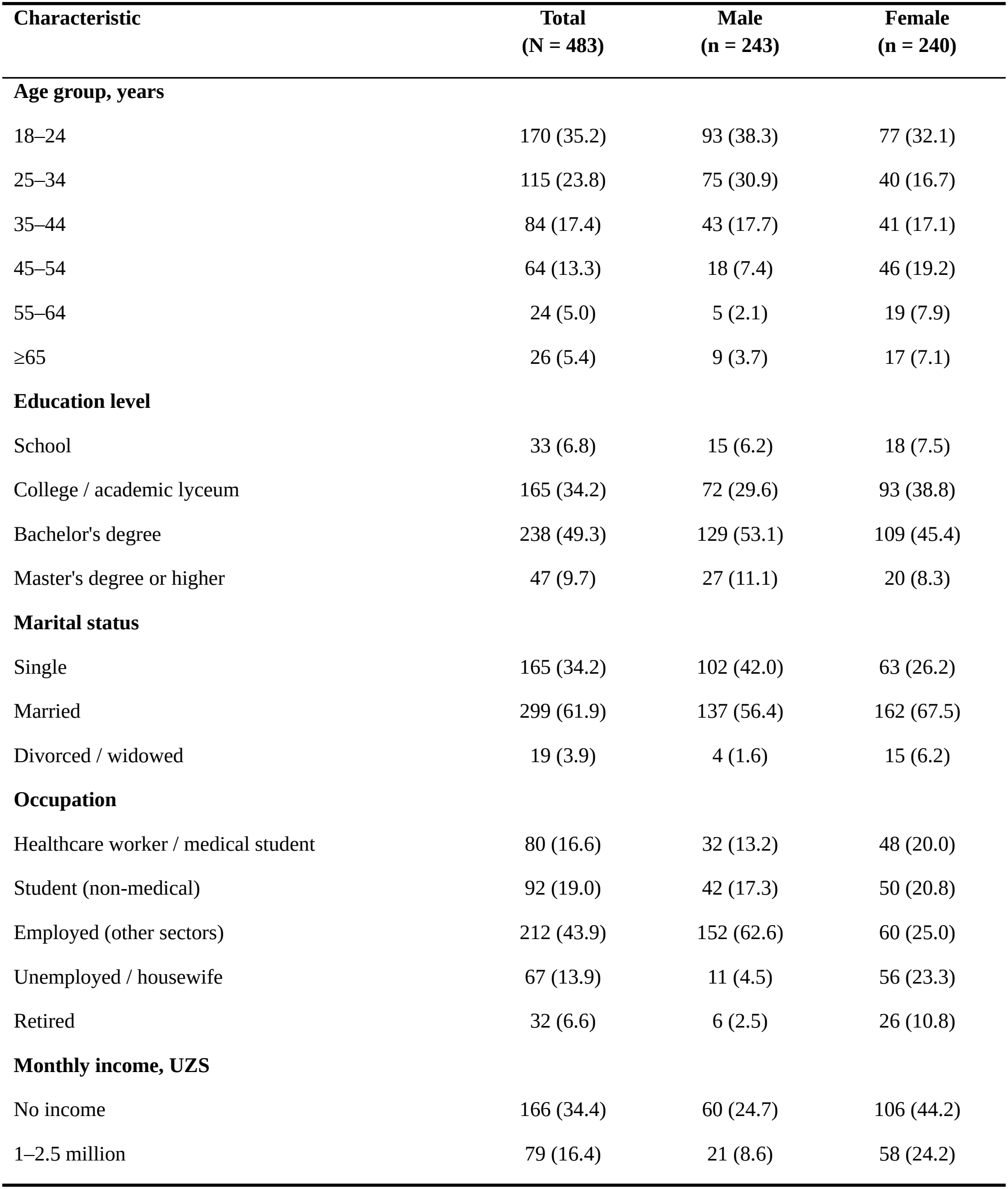
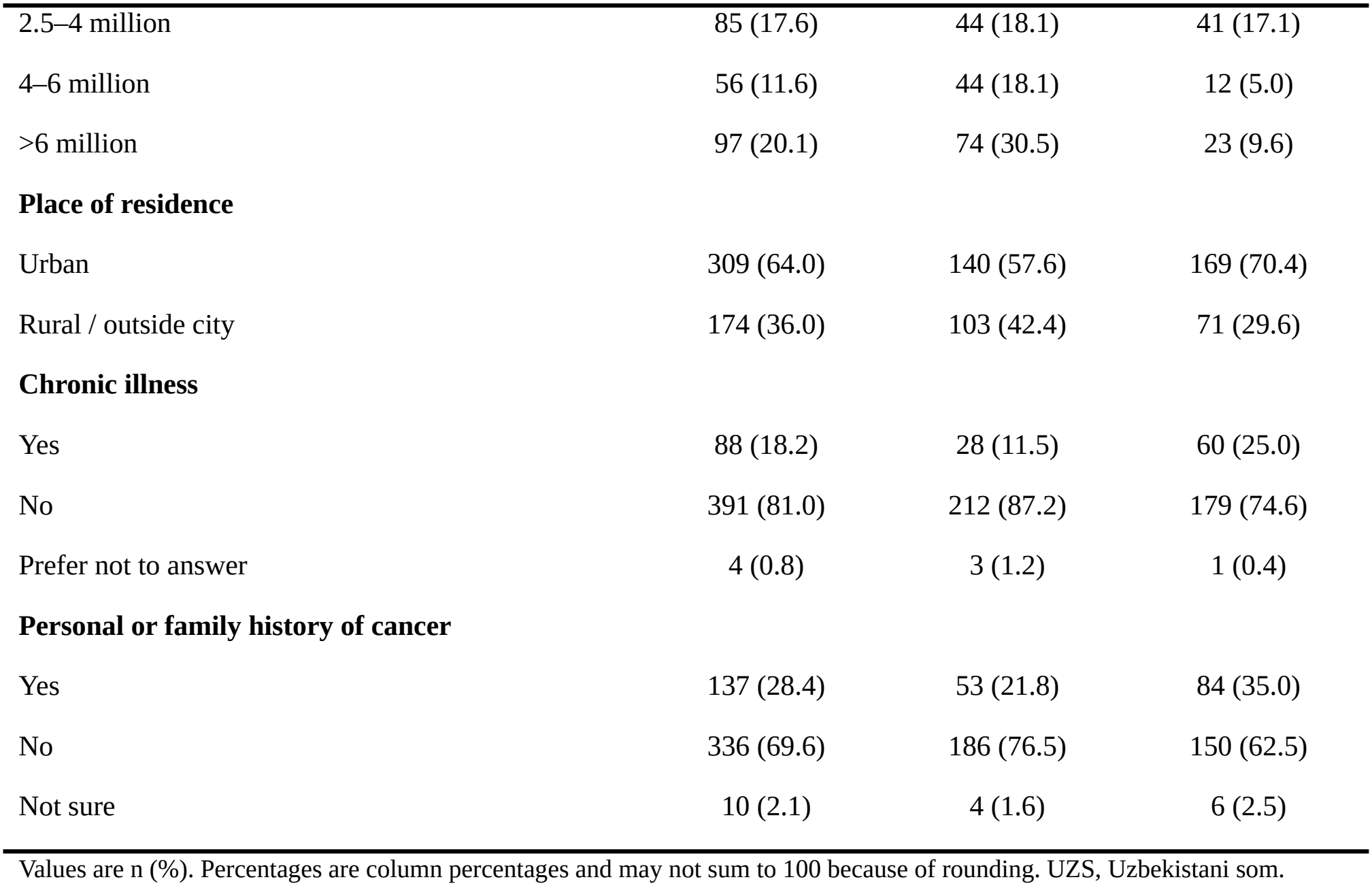
Socio-demographic and health characteristics of participants (N = 483).

### 3.2 Awareness and knowledge of screening tests

Overall, 191 participants (39.5%; 95% CI 35.3–44.0) had heard of cancer screening. Mammography was the most frequently recognised screening test (44.9%), followed by CT (33.3%), whereas the Pap test (19.5%), colonoscopy (14.7%) and the PSA test (14.3%) were recognised by fewer than one in five participants; one-third (32.5%) could not identify any screening test. More than half (56.7%) correctly identified the purpose of screening, and 47.4% recognised that recommendations are age-specific. The mean knowledge score was 2.33 ± 1.93 of 7 (median 2, IQR 1–4); only 38 participants (7.9%; 95% CI 5.8–10.6) had good knowledge, and 85.7% had poor knowledge (Table 2).

**Table 2.** Knowledge of and attitudes toward cancer screening among participants (N = 483).

| **Item** | **n (%)** | **95% CI** |
|---|---|---|
| **KNOWLEDGE** |  |  |
| **Heard of cancer screening** |  |  |
| Yes | 191 (39.5) | 35.3–44.0 |
| **Screening tests known (multiple answers possible)** |  |  |
| Mammography | 217 (44.9) | 40.5–49.4 |
| Pap test | 94 (19.5) | 16.2–23.2 |
| Colonoscopy | 71 (14.7) | 11.8–18.1 |
| PSA test | 69 (14.3) | 11.4–17.7 |
| Regular skin check | 73 (15.1) | 12.2–18.6 |
| CT scan | 161 (33.3) | 29.3–37.7 |
| None of the above | 157 (32.5) | 28.5–36.8 |
| **Which statement about cancer screening is correct?** |  |  |
| Screening detects cancer early and improves outcomes | 274 (56.7) | 52.3–61.1 |
| Screening is needed only if symptoms appear | 32 (6.6) | 4.7–9.2 |
| Screening is harmful and should be avoided | 11 (2.3) | 1.3–4.0 |
| I don't know | 166 (34.4) | 30.3–38.7 |
| **Is cancer screening more important for specific age groups?** |  |  |
| Yes | 229 (47.4) | 43.0–51.9 |
| No | 109 (22.6) | 19.1–26.5 |
| Not sure | 145 (30.0) | 26.1–34.3 |
| **Overall knowledge level** |  |  |
| Good (≥80%) | 38 (7.9) | 5.8–10.6 |
| Moderate (60–79%) | 31 (6.4) | 4.6–9.0 |
| Poor (<60%) | 414 (85.7) | 82.3–88.6 |
| **Knowledge score (0–7), mean (SD); median (IQR)** | 2.33 (1.93); 2 (1–4) |  |
| **ATTITUDES** |  |  |
| **Regular cancer screening is important** |  |  |
| Yes | 283 (58.6) | 54.1–62.9 |
| No | 111 (23.0) | 19.5–26.9 |
| Not sure | 89 (18.4) | 15.2–22.1 |
| **Confidence in own knowledge about cancer screening** |  |  |
| Very confident | 83 (17.2) | 14.1–20.8 |
| Somewhat confident | 230 (47.6) | 43.2–52.1 |
| Not confident | 167 (34.6) | 30.5–38.9 |
| Not sure | 3 (0.6) | 0.2–1.8 |
| **Plans to undergo cancer screening** |  |  |
| Yes, within 6 months | 68 (14.1) | 11.3–17.5 |
| Yes, within 1 year | 65 (13.5) | 10.7–16.8 |
| Not sure | 70 (14.5) | 11.6–17.9 |
| No | 280 (58.0) | 53.5–62.3 |
| **Willing to participate in screening education programmes** |  |  |
| Yes | 161 (33.3) | 29.3–37.7 |
| Maybe | 196 (40.6) | 36.3–45.0 |
| No | 126 (26.1) | 22.4–30.2 |
| **Overall attitude** |  |  |
| Positive attitude (score ≥3 of 4) | 154 (31.9) | 27.9–36.2 |
| Less positive attitude (score <3) | 329 (68.1) | 63.8–72.1 |

Values are n (%) with Wilson 95% confidence intervals. Knowledge score: 1 point each for having heard of screening (and naming ≥1 test), knowing mammography, Pap test, colonoscopy and PSA, choosing the correct statement, and recognising age-specific screening. Good ≥80%, moderate 60–79%, poor <60% of the maximum score (Bloom's cut-off). CT and regular skin check are shown but not scored. Attitude score (0–4): 1 point each for considering screening important, being somewhat/very confident, planning screening, and willingness to join education programmes; mean (SD) 1.84 (1.27), median (IQR) 2 (1–3). Positive attitude = score ≥3.

### 3.3 Attitudes toward screening

More than half of participants (58.6%) considered regular screening important, but only 17.2% felt very confident in their knowledge, and 58.0% had no plans to be screened. One-third (33.3%) were willing to take part in screening education programmes, and a further 40.6% were undecided. Overall, 154 participants (31.9%; 95% CI 27.9–36.2) had a positive attitude (mean score 1.84 ± 1.27 of 4; median 2, IQR 1–3) (Table 2).

### 3.4 Screening practice

In total, 126 participants (26.1%; 95% CI 22.4–30.2) had undergone at least one screening test other than CT. Mammography (13.0%) and the Pap test (8.3%) were the most frequently reported tests, whereas colonoscopy was rare (2.3%). Among guideline-eligible groups, 36.9% of women aged 45–64 years had ever had a mammogram and 17.8% of women aged 25–64 years a Pap test, whereas only 3.5% of adults aged ≥45 years had had a colonoscopy, none of the 50 participants aged ≥55 years, and 1 of 14 men aged ≥55 years a PSA test. A doctor’s recommendation was the most frequently reported factor in the decision to be screened (50.7%) (Table 3).

**Table 3.** Cancer screening practice among participants (N = 483).

| **Item** | **n (%)** | **95% CI** |
|---|---|---|
| **Screening tests ever undergone (multiple answers possible)** |  |  |
| Mammography | 63 (13.0) | 10.3–16.3 |
| Pap test | 40 (8.3) | 6.1–11.1 |
| CT scan | 30 (6.2) | 4.4–8.7 |
| PSA test | 21 (4.3) | 2.9–6.6 |
| Skin examination | 20 (4.1) | 2.7–6.3 |
| Colonoscopy | 11 (2.3) | 1.3–4.0 |
| **Overall screening history** |  |  |
| Any screening test (excluding CT) | 126 (26.1) | 22.4–30.2 |
| Any test, including CT | 144 (29.8) | 25.9–34.0 |
| None | 339 (70.2) | 66.0–74.1 |
| **Screening among guideline-eligible groups** |  |  |
| Mammography, women aged 45–64 years | 24/65 (36.9) | 26.2–49.1 |
| Pap test, women aged 25–64 years | 26/146 (17.8) | 12.5–24.8 |
| Colonoscopy, adults aged ≥45 years | 4/114 (3.5) | 1.4–8.7 |
| Colonoscopy, adults aged ≥55 years | 0/50 (0.0) | 0.0–7.1 |
| PSA test, men aged ≥55 years | 1/14 (7.1) | 1.3–31.5 |
| **Factors influencing the decision to undergo screening (multiple answers possible)** |  |  |
| Doctor's recommendation | 245 (50.7) | 46.3–55.2 |
| Personal health beliefs | 179 (37.1) | 32.9–41.5 |
| Lack of information | 89 (18.4) | 15.2–22.1 |
| Cost of screening | 80 (16.6) | 13.5–20.1 |
| Fear of diagnosis | 70 (14.5) | 11.6–17.9 |
| Availability of healthcare services | 65 (13.5) | 10.7–16.8 |
| Don't know | 10 (2.1) | 1.1–3.8 |

Values are n (%) or n/N (%) for eligible subgroups, with Wilson 95% confidence intervals. Age-eligibility is approximated from the questionnaire age bands. CT is not a recommended population screening test and is reported separately. Eligible age groups follow US Preventive Services Task Force recommendations [27–30].

### 3.5 Barriers and sources of information

The most frequently perceived barriers were lack of awareness of screening programmes (46.6%), fear of the results (45.8%) and cost (41.6%), whereas cultural or religious beliefs were rarely cited (3.1%). Reducing the cost of screening (53.8%) and raising awareness through television and radio (53.2%) were the most commonly suggested ways to encourage participation. Healthcare professionals were the most frequent source of information (49.9%), followed by official websites (38.5%) and social media (31.5%), whereas educational institutions (7.5%) and books (9.1%) were the least common (Online Resource 1, Table S1 and Fig. S1).

### 3.6 Factors associated with knowledge, attitude and practice

A medical background was the strongest independent correlate of higher knowledge (β = 2.16; 95% CI 1.70–2.62). Higher knowledge was also associated with age 35–44 years (β = 0.62; 0.06–1.19) and ≥45 years (β = 0.88; 0.38–1.39), a bachelor’s degree (β = 0.43; 0.11–0.75) or a master’s degree or higher (β = 0.87; 0.31–1.42), a personal or family history of cancer (β = 0.57; 0.21–0.94) and female sex (β = 0.56; 0.23–0.90), but not with income, marital status or residence (Table 4). A positive attitude was associated with a higher knowledge score (aOR 1.74 per point; 95% CI 1.48–2.04), chronic illness (aOR 2.51; 1.33–4.74) and female sex (aOR 1.81; 1.05–3.11). Having ever been screened was associated with a higher knowledge score (aOR 1.31 per point; 1.13–1.51) and female sex (aOR 2.16; 1.28–3.65), but not with education, income or a medical background (Table 4, Fig. 2). After false discovery rate adjustment, all of these associations remained significant except those of age 35–44 years with knowledge (adjusted p = 0.059) and of female sex with a positive attitude (adjusted p = 0.155) (Online Resource 1, Table S2).

**Fig. 2.**
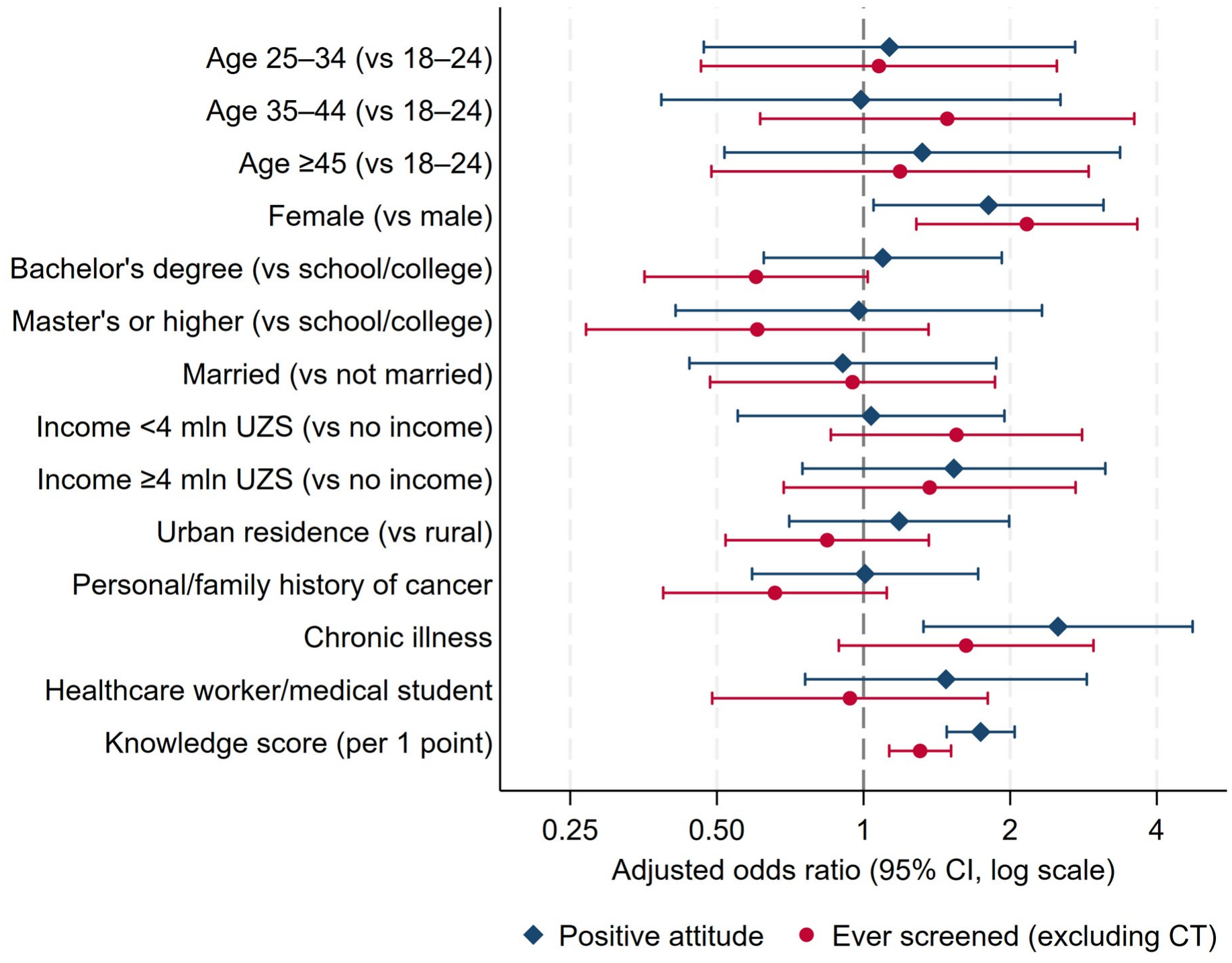
Adjusted odds ratios (95% CI) for factors associated with a positive attitude toward cancer screening and with ever having undergone a screening test (excluding CT), from multivariable logistic regression (N = 483). Both models included all variables shown. The dashed line indicates OR = 1; the x-axis is on a log scale.

**Table 4.**
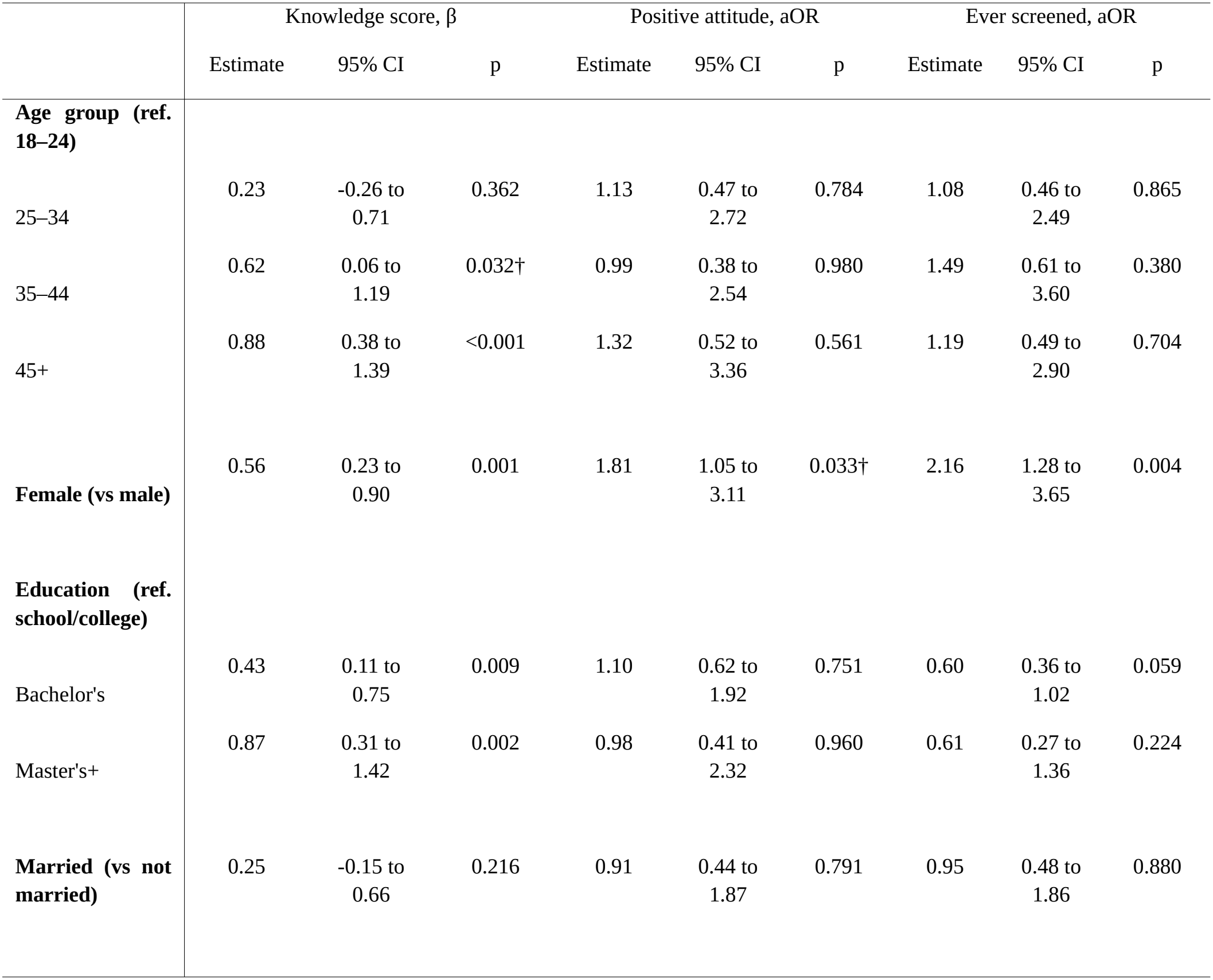
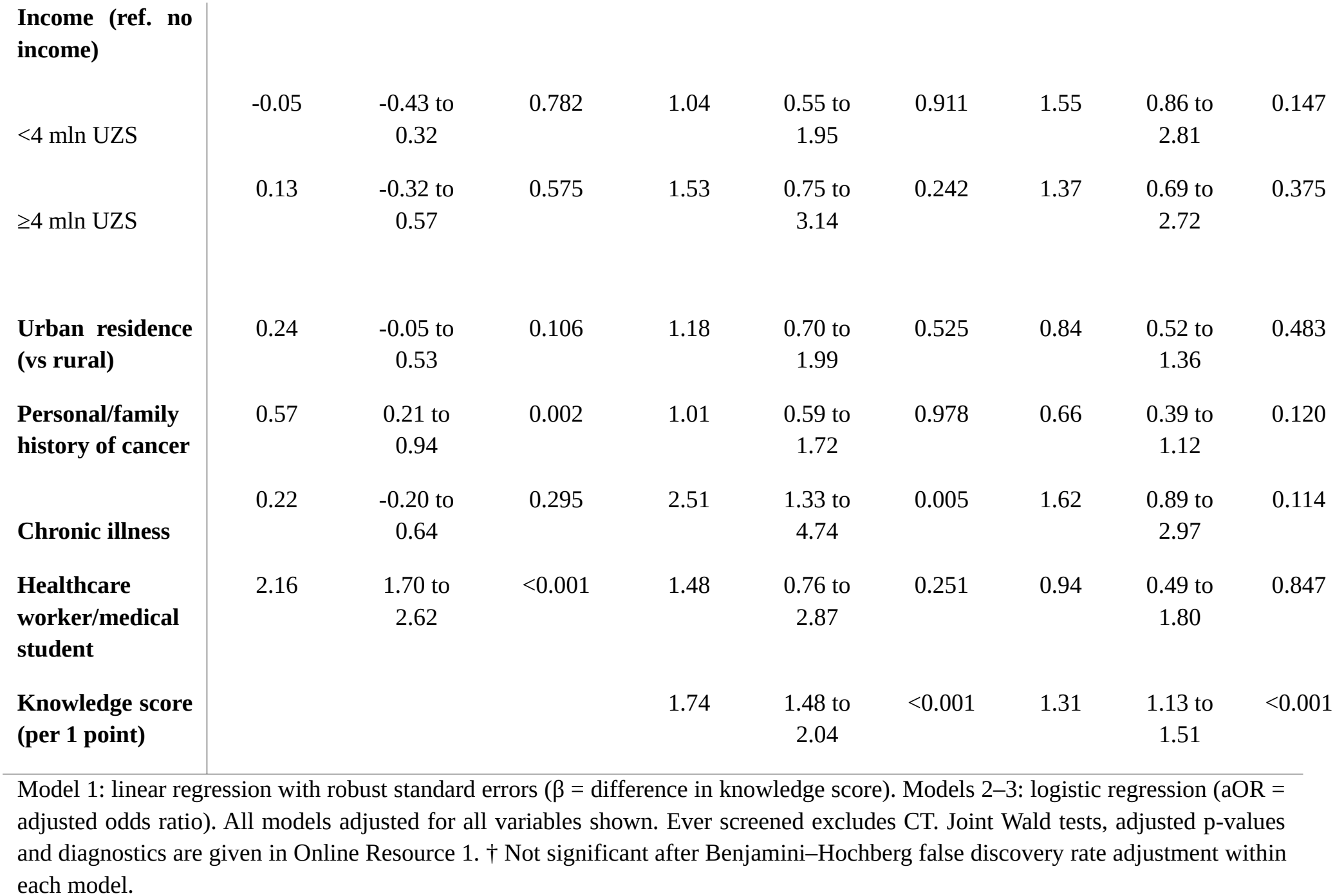
Factors associated with knowledge, attitude and screening practice (N = 483).

The models showed no multicollinearity (maximum VIF 2.93), and the knowledge model explained 39% of the variance in knowledge scores. Both logistic models were well calibrated (Hosmer–Lemeshow p = 0.51 and 0.43) and showed excellent and acceptable discrimination (AUC 0.83 and 0.72). Residual variance of the linear model increased with fitted values (Breusch–Pagan p < 0.001), supporting robust standard errors; no influential observations were found, and linear modelling of the knowledge score fitted best (Online Resource 1, Tables S3–S4 and Figs. S2–S3).

Knowledge was moderately correlated with attitude (Spearman’s ρ = 0.61) but only weakly with screening practice (ρ = 0.27), and attitude was also weakly correlated with practice (ρ = 0.26; all p < 0.001).

## 4 Discussion

This is, to our knowledge, the first study of awareness, knowledge, attitudes and practices regarding cancer screening in the general adult population of Uzbekistan. Three findings stand out. First, awareness was limited and uneven across screening technologies: mammography was widely recognised, whereas tests for cervical, colorectal and prostate cancer were known to a minority, and one in three participants mistook CT for a screening test. Second, after adjustment, income and residence were not associated with knowledge, which instead reflected medical training, age, education and personal experience of cancer. Third, knowledge translated into favourable attitudes far more than into screening.

Awareness in our sample was lower than in Saudi Arabia, where 60.4% of adults had heard of screening [12], but showed the same skew towards breast cancer: in Saudi Arabia, fewer than one in three adults recognised colorectal or prostate cancer as screenable [12], and in Iran fewer than half of adults knew colorectal screening tests [38]. Similar gaps have been reported for cervical cancer in Uganda [39] and for colorectal cancer in China, where most patients with advanced disease had been unaware of screening before diagnosis [40]. The relatively high recognition of mammography in Uzbekistan probably reflects media attention to breast cancer, whereas no organised programme exists for colorectal or prostate cancer. The finding that one-third of participants considered CT a screening test deserves attention. Low-dose CT is recommended only for high-risk smokers [22], and this misconception may reflect familiarity with CT as a widely available diagnostic technology. Public information about screening should therefore explain not only which tests exist but also who should have them and why.

Knowledge was most strongly associated with a medical background, and after adjustment for this, income, marital status and residence were not independently associated with knowledge. This contrasts with studies from Uganda, China and Iran, in which higher income or urban residence was associated with greater knowledge [19, 39, 40]. In our sample, socioeconomic advantage probably overlapped with medical training and higher education. Knowledge instead appeared to be acquired through personal experience: older participants and those with a personal or family history of cancer knew more, regardless of income, as older adults in Iran were more aware of cancer warning signs [19]. The higher knowledge among women is consistent with findings from Pakistan [20] and probably reflects more frequent contact with reproductive health services. These findings suggest that knowledge about screening in Uzbekistan is gained mainly through contact with the health system or with the disease itself, so educational efforts should target younger adults, men and people without a medical background.

The most important finding is the gap between knowledge and practice. Knowledge was moderately correlated with attitude but only weakly with screening, and each additional knowledge point was associated with only a modest increase in the odds of having been screened. A similar pattern has been reported in very different settings. In Ghana, 84% of women were aware of breast cancer screening and of mammography, yet only about 10% had practised any screening method [13]. Among university students in Uganda, knowledge of cervical screening correlated only weakly with practice [41], and in Tehran, most adults believed that screening improves survival, but uptake remained low [19]. In northern Tanzania, only 9.5% of men at risk had ever had prostate screening [42]. Together with the Saudi data [12], these studies indicate that knowledge is necessary but not sufficient for screening uptake.

Our data suggest that this gap reflects structural rather than individual barriers. Participants with a medical background had by far the highest knowledge but were no more likely to have been screened than others. If lack of information were the main barrier, healthcare workers would be expected to have the highest uptake. Participants themselves identified a doctor’s recommendation as the main reason for screening, and cost and fear of the results as the main barriers, as did physicians in Pakistan [20]. In countries with high participation, screening is driven by systematic invitation rather than individual initiative. Where screening is opportunistic and depends on individuals seeking tests themselves, as it largely has been in Uzbekistan, awareness alone is therefore unlikely to raise uptake; active invitation, free testing and communication that addresses fear of a cancer diagnosis are likely to matter more.

Women were more than twice as likely as men to have been screened. This is partly structural: two of the five tests asked about apply only to women, and screening services have focused on women’s cancers, so men are not reached by any organised programme. Only one of 14 men aged 55 years or older had ever had a PSA test. Low PSA uptake is not necessarily undesirable, because guidelines recommend individual, informed decision-making [30], but informed choice requires knowledge: in Kazakhstan, 76.4% of men attending prostate screening had no information about it [43], and in Tanzania embarrassment and feeling healthy deterred men at risk [42]. More concerning is the near absence of colorectal screening: only 3.5% of adults aged 45 years or older had ever had a colonoscopy, and none of those aged 55 years or older, mirroring findings from Iran [38]. Because screening reduces colorectal cancer incidence and mortality [29], extending organised screening to colorectal cancer, for example with stool-based testing in primary care followed by colonoscopy for positive results, would be a logical next step.

The barriers that participants reported point to practical rather than cultural obstacles. Lack of awareness, fear of the results and cost were each cited by more than 40% of participants, whereas cultural or religious beliefs were cited by only 3.1%, in contrast to qualitative studies from Iran [9]. Because cervical and breast screening is offered free of charge within the national programme, the perception of cost as a major barrier suggests that free services are not yet widely known, so communicating that screening is free should be a priority. Healthcare professionals were both the most frequent source of information and the strongest reported motivator, as in Saudi Arabia [12], whereas radio was the main source in rural Uganda [39]. Primary care physicians are therefore well placed to deliver screening invitations. Digital channels can support this role: official websites and social media were among the most frequent sources of information, and social media and mobile health (mHealth) interventions have been shown to increase screening participation [44], while tailored community education improves screening knowledge and intention [14, 45]. Educational institutions were rarely a source of information (7.5%), indicating an opportunity to include cancer prevention and screening in school and university curricula.

This study included men and women from all 14 administrative regions, used questionnaires in both scripts of Uzbek, assessed uptake against guideline-based eligibility and used multivariable models with diagnostic checks and adjustment for multiple comparisons. Several limitations should be considered. First, participants were recruited by non-probability sampling, so health facility users, younger adults and those with a medical background were probably over-represented and some regions contributed few participants. Knowledge and uptake in the general population are therefore likely to be lower than our estimates, and the findings may not be generalisable to the whole population. Second, screening history was self-reported and may be affected by recall and social desirability bias, and we did not ask whether tests were performed for screening or for symptoms, so some reported tests were probably diagnostic. Third, age was collected in categories, so guideline eligibility could only be approximated, and the small number of older men limited the precision of estimates for prostate screening. Fourth, the questionnaire was pilot-tested but not formally validated, and the attitude scale showed modest internal consistency. Finally, the cross-sectional design does not allow causal inference.

## 5 Conclusions

Awareness and knowledge of cancer screening tests among adults in Uzbekistan are low and concentrated on mammography, and knowing about screening does not ensure that people are screened. The weak link between knowledge and practice, even among healthcare workers, suggests that information campaigns alone are unlikely to increase participation. Physician-initiated invitation, clear communication that screening is free, accurate information about which technologies are appropriate for whom, and extension of organised screening to colorectal cancer and to men are needed.

## Supporting information

Online Resource 1: Supplementary Tables S1-S4 and Figures S1-S3

## Acknowledgements

The authors thank Central Asian University for its institutional and financial support during the pilot phase and data collection, and all participants who generously gave their time to complete the survey. The authors also thank Mr. M. Khaydarov, a medical resident of Akfa Medline University Hospital in Tashkent, for preparing the original map used in Fig. 1.

## Declarations

### Ethics approval

This study was performed in line with the principles of the Declaration of Helsinki. Approval was granted by the Ethics Committee of Central Asian University, Tashkent, Uzbekistan (approval code CAU-IRB-2025-031).

### Consent to participate

Verbal informed consent was obtained from all individual participants before data collection. The purpose, expected duration and voluntary nature of the survey were explained to each participant, and the questionnaires were anonymous.

### Consent to publish

Not applicable. The manuscript contains no individual person’s data in any form.

### Data availability

The datasets generated and analysed during the current study are available from the corresponding author on reasonable request.

### Author contributions

Asadbek Dadaboev: conceptualisation, methodology, questionnaire development, data collection, data curation, writing (original draft) and writing (review and editing). Azizbek Abdurashidov: formal analysis (statistical analysis) and validation. Akmaljon Muydinov: interpretation of results and writing (review and editing). All authors read and approved the final manuscript.

## References

1. International Agency for Research on Cancer. CanScreen5 country fact sheet: Uzbekistan. 2023. https://canscreen5.iarc.fr/?page=countryfactsheetnew&q=UZB. Accessed 20 Feb 2025

2. Ferlay J, Ervik M, Lam F, Laversanne M, Colombet M, Mery L, et al. Global Cancer Observatory: Cancer Today. Lyon: International Agency for Research on Cancer; 2024. https://gco.iarc.who.int/today. Accessed 23 Feb 2025

3. Sung H, Ferlay J, Siegel RL, Laversanne M, Soerjomataram I, Jemal A, et al. Global cancer statistics 2020: GLOBOCAN estimates of incidence and mortality worldwide for 36 cancers in 185 countries. CA Cancer J Clin. 2021;71:209–49. 10.3322/caac.21660

4. National Cancer Institute. Screening tests. 2025. https://www.cancer.gov/about-cancer/screening/screening-tests. Accessed 20 Feb 2025

5. Loud JT, Murphy J. Cancer screening and early detection in the 21st century. Semin Oncol Nurs. 2017;33:121–8. 10.1016/j.soncn.2017.02.002

6. Cardoso R, Guo F, Heisser T, et al. Overall and stage-specific survival of patients with screen-detected colorectal cancer in European countries: a population-based study in 9 countries. Lancet Reg Health Eur. 2022;21:100458. 10.1016/j.lanepe.2022.100458

7. NORC at the University of Chicago. New research highlights just one in seven diagnosed cancers found by a recommended screening test. 2022. https://www.norc.org/research/library/new-research-highlights-just-one-in-seven-diagnosed-cancers-foun.html. Accessed 20 Feb 2025

8. Zhetpisbayeva I, Rommel A, Kassymbekova F, Semenova Y, Sarmuldayeva S, Giniyat A, et al. Cervical cancer trend in the Republic of Kazakhstan and attitudes towards cervical cancer screening in urban and rural areas. Sci Rep. 2024;14:13731. 10.1038/s41598-024-64566-8

9. Bayrami R, Taghipour A, Ebrahimipour H. Personal and socio-cultural barriers to cervical cancer screening in Iran, patient and provider perceptions: a qualitative study. Asian Pac J Cancer Prev. 2015;16:3729–34. 10.7314/apjcp.2015.16.9.3729

10. Afsah YR, Kaneko N. Barriers to cervical cancer screening faced by immigrant Muslim women: a systematic scoping review. BMC Public Health. 2023;232375. 10.1186/s12889-023-17309-9

11. Ahmed HAA, Abbas MH, Hussein HA, et al. Cervical cancer screening uptake in Arab countries: a systematic review with meta-analysis. BMC Cancer. 2024;24:1438. 10.1186/s12885-024-13204-7

12. Elmaghraby DA, Alshalla AA, Alyahyan A, Altaweel M, Al Ben Hamad AM, Alhunfoosh KM, et al. Public knowledge, practice, and attitude regarding cancer screening: a community-based study in Saudi Arabia. Int J Environ Res Public Health. 2023;20:1114. 10.3390/ijerph20021114

13. Shirazu I, Mumuni AN, Mensah YB, Sackey TA, Hasford F, Awua AK, et al. Awareness and knowledge on breast cancer screening among reproductive aged women in some parts of Ghana. Health Technol. 2024;14:317–27. 10.1007/s12553-023-00812-9

14. Agide FD, Garmaroudi G, Sadeghi R, Shakibazadeh E, Yaseri M, Koricha ZB, et al. A systematic review of the effectiveness of health education interventions to increase cervical cancer screening uptake. Eur J Public Health. 2018;28:1156–62. 10.1093/eurpub/cky197

15. World Health Organization. Major milestone reached as 100 countries have introduced HPV vaccine into national schedule. 2019. https://www.who.int/news-room/detail/31-10-2019-major-milestone-reached-as-100-countries-have-introduced-hpv-vaccine-into-national-schedule. Accessed 28 Nov 2026

16. UNICEF Uzbekistan. Introduction of HPV vaccine in Uzbekistan: results of the first round of vaccination against HPV. 2020. https://www.unicef.org/uzbekistan/en/HPVvaccine-first-round. Accessed 28 Nov 2026

17. von Elm E, Altman DG, Egger M, Pocock SJ, Gøtzsche PC, Vandenbroucke JP, et al. The Strengthening the Reporting of Observational Studies in Epidemiology (STROBE) statement: guidelines for reporting observational studies. J Clin Epidemiol. 2008;61:344–9. 10.1016/j.jclinepi.2007.11.008

18. Cochran WG. Sampling techniques. 3rd ed. New York: Wiley; 1977.

19. Akbari P, Nemati S, Nahvijou A, Bolourinejad P, Forbes L, Zendehdel K. Survey of awareness and beliefs about cancer (ABC) in Tehran Province, Iran. BMC Cancer. 2024;24:579. 10.1186/s12885-024-12211-y

20. Aslam A, Mustafa AG, Hussnain A, Saeed H, Nazar F, Amjad M, et al. Assessing awareness, attitude, and practices of breast cancer screening and prevention among the general public and physicians in Pakistan: a nation with the highest breast cancer incidence in Asia. Int J Breast Cancer. 2024;2024:2128388. 10.1155/2024/2128388

21. US Preventive Services Task Force. Screening for skin cancer: US Preventive Services Task Force recommendation statement. JAMA. 2023;329:1290–5. 10.1001/jama.2023.4342

22. US Preventive Services Task Force. Screening for lung cancer: US Preventive Services Task Force recommendation statement. JAMA. 2021;325:962–70. 10.1001/jama.2021.1117

23. Bloom BS. Learning for mastery. Eval Comment. 1968;1(2):1–12.

24. Juttla PK, Ndiritu M, Milliano F, Odongo AO, Mwancha-Kwasa M. Knowledge, attitudes and practices towards COVID-19 among healthcare workers: a cross-sectional survey from Kiambu County, Kenya. PLoS One. 2024;19:e0297335. 10.1371/journal.pone.0297335

25. Kuder GF, Richardson MW. The theory of the estimation of test reliability. Psychometrika. 1937;2:151–60. 10.1007/BF02288391

26. Tavakol M, Dennick R. Making sense of Cronbach’s alpha. Int J Med Educ. 2011;2:53–5. 10.5116/ijme.4dfb.8dfd

27. Nicholson WK, Silverstein M, Wong JB, et al. Screening for breast cancer: US Preventive Services Task Force recommendation statement. JAMA. 2024;331:1918–30. 10.1001/jama.2024.5534

28. Curry SJ, Krist AH, Owens DK, et al. Screening for cervical cancer: US Preventive Services Task Force recommendation statement. JAMA. 2018;320:674–86. 10.1001/jama.2018.10897

29. Davidson KW, Barry MJ, Mangione CM, et al. Screening for colorectal cancer: US Preventive Services Task Force recommendation statement. JAMA. 2021;325:1965–77. 10.1001/jama.2021.6238

30. Grossman DC, Curry SJ, Owens DK, et al. Screening for prostate cancer: US Preventive Services Task Force recommendation statement. JAMA. 2018;319:1901–13. 10.1001/jama.2018.3710

31. Wilson EB. Probable inference, the law of succession, and statistical inference. J Am Stat Assoc. 1927;22:209–12. 10.1080/01621459.1927.10502953

32. Altman DG, Royston P. The cost of dichotomising continuous variables. BMJ. 2006;332:1080. 10.1136/bmj.332.7549.1080

33. Peduzzi P, Concato J, Kemper E, Holford TR, Feinstein AR. A simulation study of the number of events per variable in logistic regression analysis. J Clin Epidemiol. 1996;49:1373–9. 10.1016/S0895-4356(96)00236-3

34. Kim JH. Multicollinearity and misleading statistical results. Korean J Anesthesiol. 2019;72:558–69. 10.4097/kja.19087

35. Hosmer DW, Lemeshow S, Sturdivant RX. Applied logistic regression. 3rd ed. Hoboken: Wiley; 2013.

36. Hanley JA, McNeil BJ. The meaning and use of the area under a receiver operating characteristic (ROC) curve. Radiology. 1982;143:29–36. 10.1148/radiology.143.1.7063747

37. Schober P, Boer C, Schwarte LA. Correlation coefficients: appropriate use and interpretation. Anesth Analg. 2018;126:1763–8. 10.1213/ANE.0000000000002864

38. Majidi A, Majidi S, Salimzadeh S, Khazaee-Pool M, Sadjadi A, Salimzadeh H, et al. Cancer screening awareness and practice in a middle income country; a systematic review from Iran. Asian Pac J Cancer Prev. 2017;18:3187–94. 10.22034/APJCP.2017.18.12.3187

39. Mukama T, Ndejjo R, Musabyimana A, Halage AA, Musoke D. Women’s knowledge and attitudes towards cervical cancer prevention: a cross sectional study in Eastern Uganda. BMC Womens Health. 2017;17:9. 10.1186/s12905-017-0365-3

40. Xu HF, Gu XF, Wang XH, Wang WJ, Du LB, Duan SX, et al. Knowledge and awareness of colorectal cancer risk factors, screening, and associated factors in advanced colorectal cancer patients: a multicenter cross-sectional study in China. Ann Transl Med. 2022;10:354. 10.21037/atm-22-1019

41. Usman IM, Chama N, Aigbogun EO Jr, Kabanyoro A, Kasozi KI, Usman CO, et al. Knowledge, attitude, and practice toward cervical cancer screening among female university students in Ishaka Western Uganda. Int J Womens Health. 2023;15:611–20. 10.2147/IJWH.S404845

42. Ngowi BN, Mremi A, Mbwambo OJ, Mitao MP, Nyindo M, Mteta KA, et al. Prostate cancer knowledge and barriers to screening among men at risk in northern Tanzania: a community-based study. Cancer Treat Res Commun. 2024;39:100811. 10.1016/j.ctarc.2024.100811

43. Shamsutdinova A, Turdaliyeva B, Tanabayeva S, Omarova A, Saliev T, Tanabayev B, et al. Screening for breast, cervical and prostate cancers in Kazakhstan: key factors and psychological aspects. Asian Pac J Cancer Prev. 2023;24:2515–22. 10.31557/APJCP.2023.24.7.2515

44. Ruco A, Dossa F, Tinmouth J, Llovet D, Jacobson J, Kishibe T, et al. Social media and mHealth technology for cancer screening: systematic review and meta-analysis. J Med Internet Res. 2021;23:e26759. 10.2196/26759

45. Wu S, Chalela P, Ramirez AG. Changes in knowledge and awareness for a community-based cancer screening educational program. Arch Public Health. 2023;81:130. 10.1186/s13690-023-01144-w

