## Supplementary material for "Awareness, knowledge and practice of cancer screening among adults in Uzbekistan: a cross-sectional study": Online Resource 1: Supplementary Tables S1-S4 and Figures S1-S3


Journal: Health and Technology


### Contents



**Table S1** Perceived barriers to and motivators for cancer screening ... 2

**Table S2** Unadjusted and false discovery rate-adjusted p-values and joint Wald tests for the multivariable models ... 3

**Table S3** Model diagnostics ... 4

**Table S4** Sensitivity analysis: linear versus median regression for the knowledge score ... 5

**Fig. S1** Sources of information about cancer and cancer screening ... 6

**Fig. S2** Receiver operating characteristic curves of the logistic regression models ... 7

**Fig. S3** Residual diagnostics of the linear regression model ... 8

**Table S1** Perceived barriers to and motivators for cancer screening (N = 483)

| Item | n (%) | 95% CI |
| --- | --- | --- |
| **Perceived reasons for not undergoing screening** | | |
| Lack of awareness of screening programmes | 225 (46.6) | 42.2–51.0 |
| Fear of screening results | 221 (45.8) | 41.4–50.2 |
| Cost of screening | 201 (41.6) | 37.3–46.1 |
| Lack of time or access | 154 (31.9) | 27.9–36.2 |
| Not considering themselves at risk | 128 (26.5) | 22.8–30.6 |
| Cultural or religious beliefs | 15 (3.1) | 1.9–5.1 |
| Don't know | 16 (3.3) | 2.0–5.3 |
| **Suggested ways to encourage screening** | | |
| Reduce the cost of screening | 260 (53.8) | 49.4–58.2 |
| Awareness through TV and radio | 257 (53.2) | 48.8–57.6 |
| More accessible screening (e.g., mobile clinics) | 150 (31.1) | 27.1–35.3 |
| Incentives (discounts, rewards) | 120 (24.8) | 21.2–28.9 |
| Confidentiality and privacy | 89 (18.4) | 15.2–22.1 |

Values are n (%) with Wilson 95% confidence intervals. Multiple answers were possible, so percentages do not sum to 100. Sources of information are shown in Fig. S1.

**Table S2** Unadjusted and Benjamini–Hochberg false discovery rate (FDR)-adjusted p-values, and joint Wald tests for multi-category variables, in the three multivariable models (N = 483)

| **Variable** | **Knowledge score (Model 1)** | | **Positive attitude (Model 2)** | | **Ever screened (Model 3)** | |
| --- | --- | --- | --- | --- | --- | --- |
| | **p** | **FDR-adjusted p** | **p** | **FDR-adjusted p** | **p** | **FDR-adjusted p** |
| **Age group (ref. 18–24), joint test** | **0.002** | | **0.866** | | **0.762** | |
| 25–34 | 0.362 | 0.428 | 0.784 | 0.980 | 0.865 | 0.880 |
| 35–44 | 0.032 | 0.059 | 0.980 | 0.980 | 0.380 | 0.592 |
| ≥45 | <0.001 | 0.004 | 0.561 | 0.980 | 0.704 | 0.880 |
| Female (vs male) | 0.001 | 0.005 | 0.033 | 0.155 | 0.004 | 0.026 |
| **Education (ref. school/college), joint test** | **0.001** | | **0.936** | | **0.139** | |
| Bachelor's | 0.009 | 0.019 | 0.751 | 0.980 | 0.059 | 0.276 |
| Master's or higher | 0.002 | 0.006 | 0.960 | 0.980 | 0.224 | 0.448 |
| Married (vs not married) | 0.216 | 0.312 | 0.791 | 0.980 | 0.880 | 0.880 |
| **Income (ref. no income), joint test** | **0.639** | | **0.403** | | **0.349** | |
| <4 mln UZS | 0.782 | 0.782 | 0.911 | 0.980 | 0.147 | 0.343 |
| ≥4 mln UZS | 0.575 | 0.623 | 0.242 | 0.703 | 0.375 | 0.592 |
| Urban residence (vs rural) | 0.106 | 0.172 | 0.525 | 0.980 | 0.483 | 0.677 |
| Personal/family history of cancer | 0.002 | 0.006 | 0.978 | 0.980 | 0.120 | 0.337 |
| Chronic illness | 0.295 | 0.384 | 0.005 | 0.032 | 0.114 | 0.337 |
| Healthcare worker/medical student | <0.001 | <0.001 | 0.251 | 0.703 | 0.847 | 0.880 |
| Knowledge score (per 1 point) | – | – | <0.001 | <0.001 | <0.001 | 0.005 |

FDR adjustment was applied separately within each model to all estimated coefficients. Joint Wald tests assess the overall association of each multi-category variable (age group 3 df; education and income 2 df each). Model 1: linear regression with robust standard errors; Models 2 and 3: logistic regression, additionally adjusted for the knowledge score. Ever screened excludes CT.

**Table S3** Model diagnostics for the three multivariable models (N = 483)

| Diagnostic | Knowledge score (Model 1) | Positive attitude (Model 2) | Ever screened (Model 3) |
| --- | --- | --- | --- |
| Variance inflation factor, maximum (mean) | 2.93 (1.73) | 2.93 (1.73) | 2.93 (1.73) |
| Adjusted $R^2$ | 0.39 | – | – |
| Residual skewness; excess kurtosis | 0.25; 0.02 | – | – |
| Skewness–kurtosis test of residuals, p | 0.07 | – | – |
| Breusch–Pagan test, $\chi^2(1)$; p | 18.3; <0.001 | – | – |
| Maximum Cook's distance | 0.03 | – | – |
| Events / estimated parameters (events per parameter) | – | 154/14 (11.0) | 126/14 (9.0) |
| Hosmer–Lemeshow test (10 groups), p | – | 0.51 | 0.43 |
| Area under the ROC curve | – | 0.83 | 0.72 |
| Knowledge score, AIC: linear | – | 478.9 | 521.2 |
| Knowledge score, AIC: + quadratic term (LR test p) | – | 479.0 (0.17) | 522.5 (0.40) |
| Knowledge score, AIC: categorical, 8 levels (LR test p) | – | 484.0 (0.33) | 527.0 (0.40) |

VIF values are identical across models because they depend only on the shared covariates. Residual variance increased with fitted values (Breusch–Pagan test), so robust standard errors were used for Model 1. Linear modelling of the knowledge score had the lowest Akaike information criterion (AIC) in both logistic models, and neither the quadratic nor the categorical form improved fit (likelihood-ratio [LR] tests). ROC, receiver operating characteristic.

**Table S4** Sensitivity analysis: linear regression (mean) versus median (quantile) regression for the knowledge score (N = 483)

| Variable | Linear regression β (95% CI) | Median regression coefficient (95% CI) |
| --- | --- | --- |
| **Age group (ref. 18–24)** | | |
| 25–34 | 0.23 (−0.26 to 0.71) | 0.00 (−0.50 to 0.80) |
| 35–44 | 0.62 (0.06 to 1.19) | 0.21 (−0.23 to 1.00) |
| ≥45 | 0.88 (0.38 to 1.39) | 0.67 (0.00 to 1.56) |
| Female (vs male) | 0.56 (0.23 to 0.90) | 0.54 (0.00 to 1.00) |
| **Education (ref. school/college)** | | |
| Bachelor's | 0.43 (0.11 to 0.75) | 0.38 (0.00 to 1.00) |
| Master's or higher | 0.87 (0.31 to 1.42) | 1.12 (0.00 to 2.00) |
| Married (vs not married) | 0.25 (−0.15 to 0.66) | 0.46 (−0.10 to 1.00) |
| **Income (ref. no income)** | | |
| <4 mln UZS | −0.05 (−0.43 to 0.32) | 0.00 (−0.50 to 0.57) |
| ≥4 mln UZS | 0.13 (−0.32 to 0.57) | −0.04 (−0.67 to 0.75) |
| Urban residence (vs rural) | 0.24 (−0.05 to 0.53) | 0.04 (−0.25 to 0.60) |
| Personal/family history of cancer | 0.57 (0.21 to 0.94) | 0.62 (0.00 to 1.00) |
| Chronic illness | 0.22 (−0.20 to 0.64) | 0.37 (−0.50 to 1.00) |
| Healthcare worker/medical student | 2.16 (1.70 to 2.62) | 2.54 (1.67 to 3.17) |

Linear regression with robust standard errors (as in the main analysis); median regression with bootstrap 95% CIs (1000 replicates). Both models included all variables shown. Because the knowledge score takes only whole values from 0 to 7, median regression estimates and CIs are coarse; directions of association were consistent with the main analysis, with a medical background remaining the strongest correlate of knowledge.

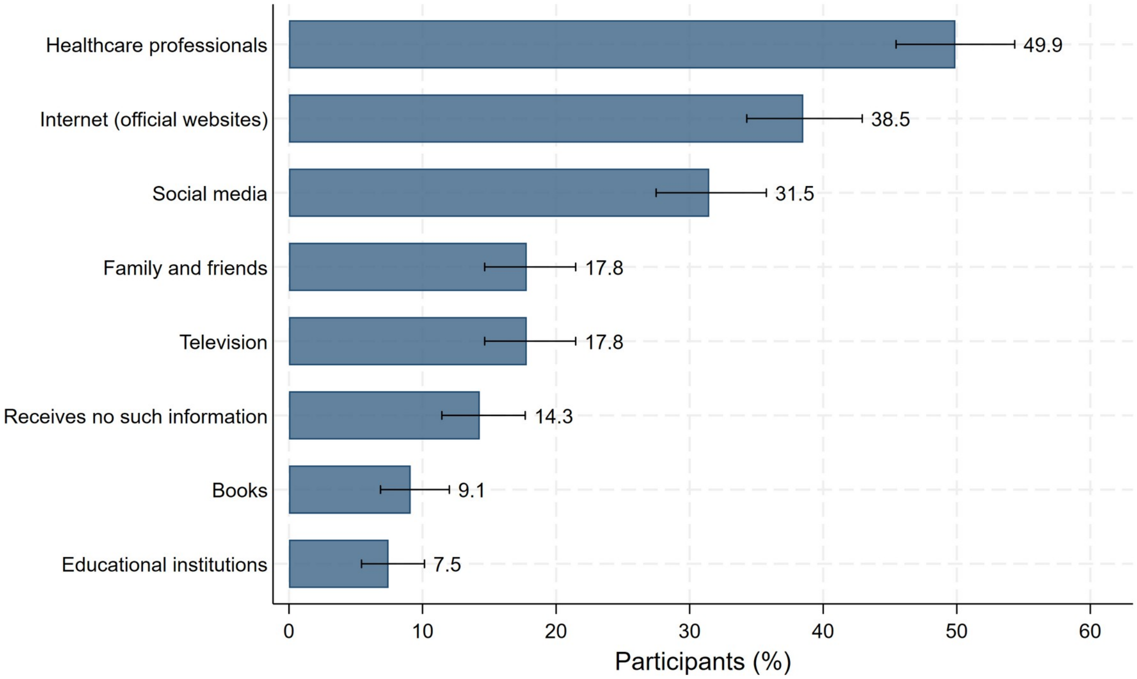


**Fig. S1** Sources of information about cancer and cancer screening (N = 483). Bars show percentages with 95% confidence intervals; multiple answers were possible

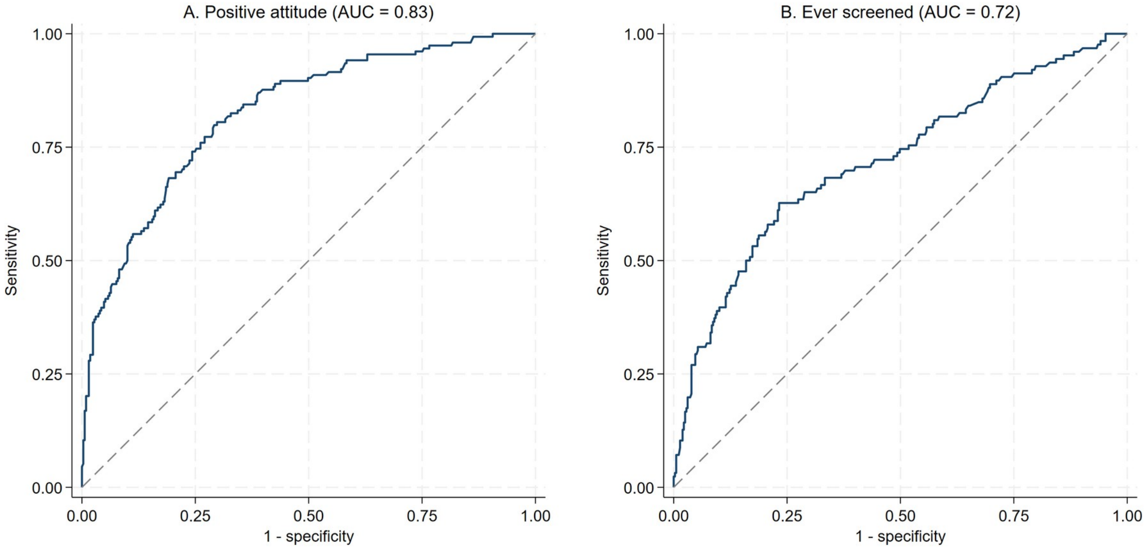


**Fig. S2** Receiver operating characteristic curves for the multivariable logistic regression models of (A) positive attitude toward cancer screening and (B) ever having undergone a screening test (excluding CT). The dashed line indicates no discrimination (AUC = 0.50). AUC, area under the curve

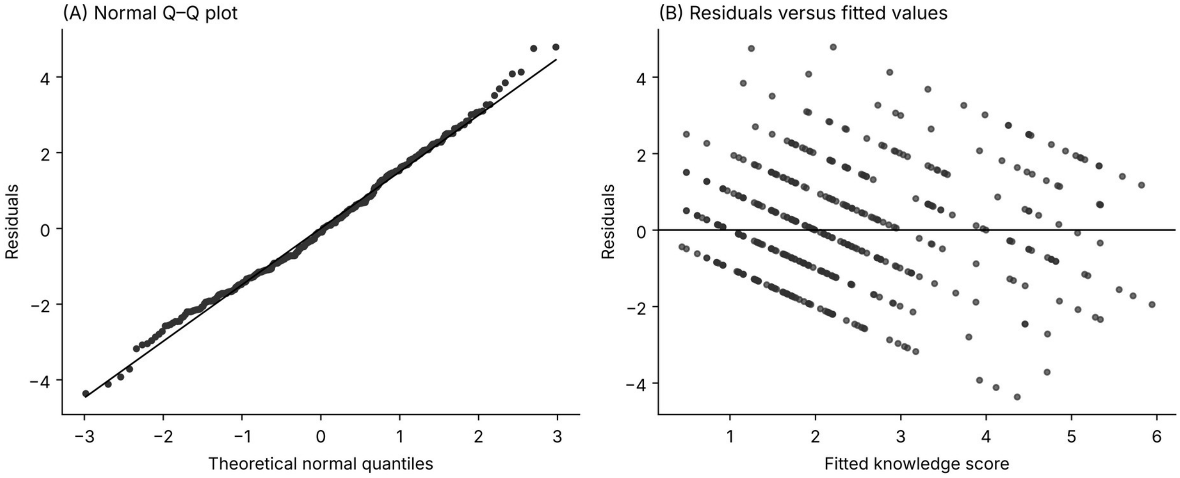


**Fig. S3** Residual diagnostics of the linear regression model for the knowledge score (Model 1): (A) normal Q–Q plot and (B) residuals versus fitted values. Diagonal bands in (B) arise because the knowledge score takes whole values only
